# The Role of Referral Letters in Strengthening Community-Based Healthcare Referral Systems in a Humanitarian Setting in Uganda

**DOI:** 10.64898/2026.12.28.26371640

**Authors:** Erick Afema, Kelvin Bwambale

## Abstract

**Background:** Community health workers (CHWs) are often the first point of contact with the health system in Uganda’s refugee settlements, and they refer patients who need further care to health facilities. Written referral letters may support this transition, but their use is inconsistent, and their relationships to patients’ care experiences is unclear. We compared care experiences of CHW-referred patients who did and did not receive a referral letter.

**Methods:** We conducted a secondary analysis of a community-based cross-sectional survey in Palabek Refugee Settlement, northern Uganda. The exposure was self-reported receipt of a written referral letter. Outcomes were delayed arrival at the facility (more than one day after referral), positive reception by health workers, receipt of expected services, and post-visit feedback to the CHW. Associations were estimated as adjusted Prevalence Ratios (aPR) using modified Poisson regression.

**Results:** Of 2,401 participants, 80.5% were female, and the average age was 34.1 years (SD 13.1). Two-thirds (66.6%) received a referral letter. Letter recipients were less likely to report delayed arrival (aPR 0.68, 95% CI: 0.57–0.81). Recipients were also more likely to report a positive reception by healthcare workers (aPR = 1.06, 95% CI: 1.03–1.10), receive expected services (aPR = 1.13, 95% CI: 1.08–1.18), and give feedback to the CHW (aPR = 1.86, 95% CI: 1.69–2.04).

**Conclusion:** Receiving a referral letter was associated with more favorable care experiences among CHW-referred clients. Longitudinal studies are needed to determine whether letters themselves improve care, and whether digital referral is feasible and effective.

## Background

Primary Health Care (PHC) is a whole-of-society approach designed to organize and strengthen national health systems, bringing essential health and well-being services closer to communities (1). It encompasses three core components: integrated health services across the life course, multi-sectoral policies and actions addressing broader determinants of health, and the empowerment of individuals, families, and communities to manage their own health (1). Global commitments recognize access to quality healthcare as a fundamental human right, positioning PHC as the cornerstone for achieving Universal Health Coverage (UHC) (2-4). Within this framework, Community Health Systems (CHS), comprising local networks of health workers, community organizations, social services, and public health programs serve as the practical, ground-level mechanism that operationalizes UHC within neighborhoods and villages (5, 6). However, forced displacement places immense strain on health systems striving to deliver equitable care. Worldwide, by the end of June 2026, 118.2 million people were forcibly displaced, including 41.7 million refugees and 69.4 million Internally Displaced Persons (IDPs). Low- and middle-income countries hosted 71% of the refugees and other people in need of international protection (7). As of November 30, 2026, Uganda hosts 2,076,494 refugees and asylum seekers, making it Africa’s largest refugee-hosting nation (8).

In Uganda’s refugee settlements, healthcare delivery follows a PHC model in which Community Health Workers (CHWs), locally known as Village Health Teams (VHTs) act as the first point of contact with the health system (9, 10). Selected by their own communities to foster trust and acceptance, CHWs are trained in health promotion and disease prevention, including campaign mobilization, health education, Risk Communication and Community Engagement (RCCE), and Community-Based Disease Surveillance (CBDS). Under the Integrated Community Case Management (iCCM) framework, they also diagnose and treat uncomplicated childhood illnesses, specifically malaria, pneumonia, and acute watery diarrhea, among children under five (11-13). Each CHW serves a designated catchment area linked to a primary health facility that provides supervision, replenishes medical supplies, and conducts regular review and coordination meetings (14-16).

Since CHWs operate within a defined scope of practice, they must routinely refer patients requiring advanced clinical care to higher-level health facilities, a process known as community healthcare referral (17, 18). Ideally, CHWs document these referrals using standardized forms or letters before sending patients to a facility. A written referral letter serves several purposes, such as documenting the CHW’s assessment, stating the reason for referral, and has a tear-off section through which the facility health worker provides feedback to the referring CHW. Despite their potential value, documentation on referral forms is inconsistently implemented. Shortages of referral forms and stationery often lead CHWs to refer patients verbally or personally escort them to the facility (15, 17, 19). In one Kenyan sub-county, none of the 40 community health volunteers included in the study had access to referral forms, prompting them to write referrals on exercise-book paper (20). Even where forms are available, documentation and record-keeping may remain inadequate. In western Uganda, only 52 referral forms were found at the health centre despite 268 patients having reportedly been referred by CHWs (21). Such gaps undermine the continuity of care by making it difficult to track referrals (22, 23).

Existing studies have focused largely on whether patients complete referrals, with comparatively less attention given to how they are received and treated upon arrival at health facilities. A scoping review of CHWs in humanitarian settings similarly identified referral completion, patient outcomes, and strategies to improve referral as key research priorities (24). However, to our knowledge, no study has compared the care experiences of CHW-referred patients who present with a written referral letter with those who do not, in a refugee settlement. Drawing on data from a community-based cross-sectional survey conducted in Palabek refugee settlement in Uganda, this study compared the care experiences of CHW-referred patients who received a written referral letter with those who did not. The findings aim to inform efforts to strengthen community-based referral systems and improve continuity of care in humanitarian settings.

## Methods

### Study design and setting

We conducted secondary analysis of a community-based cross-sectional survey conducted from 20^th^ – 25^th^ May 2024 in Palabek Refugee Settlement, Lamwo District, northern Uganda. Palabek is an active refugee-receiving settlement, with an estimated population of 82,827 refugees predominantly from South Sudan (25). The settlement is divided into 10 zones, each subdivided into blocks. PHC services are provided through three health facilities, which include Paluda Health Centre III, Akworo Health Centre II and Awich Health Centre II, each serving an estimated catchment population of 22,000–25,000. Each zone has an average of 16 CHWs, who serve as the initial point of contact between community members and the formal healthcare system. Their responsibilities include identifying individuals requiring medical attention and referring them to health facilities, which may be accompanied by a written referral letter.

### Study population, inclusion, and exclusion criteria

Eligible participants were refugees aged 18 years or older who had lived in Palabek Refugee Settlement for at least six months. They had either been referred to a health facility by a CHW themselves, or had cared for someone who was referred, at their most recent referral within the preceding 12 months. Caretakers were included so that referrals of children, and of adults who relied on a caretaker during referral, could be captured. People who were severely ill at the time of the survey and unable to take part, as observed by data collectors or self-reported, were excluded. Written or thumbprint informed consent was obtained from all participants before data collection. Participants who could not read or write gave consent by thumbprint, witnessed by the community leader accompanying the data collection team.

### Sample size determination

The parent survey’s minimum sample size of 428 was calculated using the Kish-Leslie formula, assuming a 95% confidence level, a 50% expected proportion, a 5% margin of error and 10% non-response. No separate sample size was calculated for this secondary analysis, as the sample was fixed by the parent survey. All eligible records (n = 2,401) were included. With 1,598 participants who received a referral letter and 803 who did not, the analysis had 80% power to detect a difference of approximately 6 percentage points between groups, equivalent to a prevalence ratio of about 1.12 (two-sided α = 0.05; conservative baseline proportion of 50%).

### Sampling strategy

Households were selected by simple random sampling. Each block leader in Palabek keeps a register of all households in their block. These registers were combined into a single sampling frame covering the settlement. A total of 2,683 households were randomly selected from this frame, exceeding the minimum sample size to increase precision. In each selected household, data collectors screened members for eligibility and interviewed one eligible respondent. Where more than one was eligible, one respondent was selected randomly.

For this secondary analysis, all records from the parent survey that met the inclusion criteria and had complete data on the study variables (n = 2,401) were included; no further sampling was done.

### Data collection tools and procedures

Data were collected by 21 data collectors who received a one-day orientation on administering the questionnaire, obtaining consent and research ethics. A structured, interviewer-administered questionnaire was programmed in CommCare version 2.54 (Dimagi Inc.) and administered on electronic tablets. The questionnaire was written in English and administered in English, Acholi, Nuer or Arabic, the common local languages, in which most data collectors were fluent; where a respondent was not comfortable in these languages, a volunteer interpreter translated the questions into the respondent’s language. Completed records were uploaded to a secure cloud-based server. The questionnaire captured respondents’ sociodemographic characteristics (age, sex, highest level of education, marital status and average monthly income), household size, and their experiences of the most recent CHW referral, including timeliness of arrival at the facility, experiences at the facility and perceptions of the community-based referral system. Before data collection, the questionnaire was pretested with 42 respondents in Ogili Sub-county, outside the settlement; no major changes were needed.

### Study variables

#### Exposure

The primary exposure was self-reported receipt of a written referral letter from a CHW at the most recent referral (yes/no). The standard referral letter records the patient’s demographic details (e.g. age, sex and address), complaints or symptoms, diagnosis, treatment given and reason for referral, followed by the referring CHW’s name, position and address. It also includes a tear-off section for the facility to return feedback to the CHW.

#### Outcomes

Four outcomes were examined, each representing a different stage of the referral pathway. Delayed arrival was defined as reaching the health facility more than one day after referral, derived from the reported number of days taken (“How many days did you take to arrive at the health facility?”); arrival on the same or the following day was coded as timely. The remaining outcomes were positive reception by health workers (“When you arrived at the health facility, were you received well by the health workers there?”), receipt of expected services (“Did you access the health service as expected?”) and feedback to the CHW after the facility visit (“Did you share feedback with the community health worker?”). All four outcomes were self-reported and coded as binary (yes/no).

#### Covariates

Potential confounders comprised respondent and household characteristics, illness-related factors, access to health care and geographical location. Respondent and household characteristics were sex (male/female), age group (<25, 25–34, 35–49 and ≥50 years), highest level of education (none, primary, secondary or above), estimated monthly household income in Ugandan shillings (as a continuous variable / in categories), marital status (married or cohabiting, single, widowed or divorced), household headship (yes/no), household size and World Food Programme (WFP) prioritization category. WFP categories were: category 1, the most vulnerable refugees, receiving 60% of the full food ration; category 2, moderately vulnerable refugees, receiving 30%; and category 3, the least vulnerable, receiving no food ration (26). Illness-related and access factors were perceived illness severity (minor, severe or not sure) and perceived distance to the health facility (far/near). Zone of residence was included to account for contextual differences in referral practice and access to care across the settlement.

### Data management

Data were exported from CommCare (version 2.54) and assessed for completeness, and consistency of values with the variables before analysis. Seven records with implausible ages were excluded, resulting in a final analytical sample of 2,401 respondents.

For this secondary analysis, data was accessed on 10^th^ December 2026. Authors did not have access to information that could identify individual participants during or after data collection.

### Statistical analyses

Respondent characteristics were summarized using frequencies and percentages for categorical variables and means and standard deviations for continuous variables. Differences in respondent characteristics by receipt of a referral letter were assessed using Pearson’s chi-square test for categorical variables and an independent-samples t-test for age. Unadjusted differences in three outcomes (perceived reception by healthcare workers, perceived reception of the expected healthcare services and post-referral communication) between respondents who received referral letters and those who did not were assessed using two-sided, two-sample z-tests for equality of proportions. Pearson’s chi-square test was used to compare the overall distribution of facility arrival times. Absolute differences between groups were expressed in percentage points.

Associations between receipt of a referral letter and each healthcare referral experience were estimated using modified Poisson regression with a log link and robust standard errors. This approach was selected to estimate prevalence ratios directly, given the relatively high prevalence of the outcomes (all above 10%). Crude and adjusted prevalence ratios (PRs and aPRs) were reported with corresponding 95% confidence intervals (CIs). Covariates were selected based on theoretical relevance and identified as potential confounders of the association between referral letter receipt and healthcare referral experiences, rather than statistical significance in unadjusted analyses. A consistent set of covariates was included across all four outcome models. All statistical tests were two-sided, with statistical significance defined as p < 0.05. Analyses were conducted using Stata version 14.2 (StataCorp LLC, College Station, TX, USA).

## Results

### Study participant characteristics

Of the 2,401 respondents, 1,598 (66.6%) received a referral letter from a CHW. The majority were female (80.5%), with a mean age of 34.1 years (SD = 13.1), and 76.4% reported a monthly income below UGX 50,000. In unadjusted analyses, receipt of a referral letter was significantly associated with respondent sex, household headship, monthly income, marital status and education, perceived illness severity, perceived distance to the health facility, relationship to the patient, and CHW explanation of the referral (all p < 0.05). No association was observed with age or WFP prioritization category (Table 1).

**Table 1.** Characteristics of community health worker-referred respondents, by receipt of a referral letter (N = 2,401)

| **Characteristic** | **Overall (N=2,401)** | **Received letter (n=1,598)** | **No letter (n=803)** | **p-value** |
|---|---|---|---|---|
| **Sex of respondent** |  |  |  | **<0.001<sup>a</sup>** |
| Female | 1,932 (80.5) | 1,241 (64.2) | 691 (35.8) |  |
| Male | 469 (19.5) | 357 (76.1) | 112 (23.9) |  |
| Age, years, mean (SD) | 34.1 (13.1) | 34.1 (13.0) | 34.2 (13.4) | 0.852<sup>b</sup> |
| **Age group** |  |  |  | 0.741<sup>a</sup> |
| <25 | 528 (22.0) | 356 (67.4) | 172 (32.6) |  |
| 25–34 | 915 (38.1) | 598 (65.4) | 317 (34.6) |  |
| 35–49 | 673 (28.0) | 456 (67.8) | 217 (32.2) |  |
| 50+ | 285 (11.9) | 188 (66.0) | 97 (34.0) |  |
| **Education** |  |  |  | **0.044<sup>a</sup>** |
| None/missing | 912 (38.0) | 635 (69.6) | 277 (30.4) |  |
| Primary | 1,190 (49.6) | 770 (64.7) | 420 (35.3) |  |
| Secondary+ | 299 (12.5) | 193 (64.5) | 106 (35.5) |  |
| **Marital status** |  |  |  | **0.017<sup>a</sup>** |
| Married/cohabiting | 1,581 (65.8) | 1,026 (64.9) | 555 (35.1) |  |
| Single | 332 (13.8) | 242 (72.9) | 90 (27.1) |  |
| Widowed/divorced | 488 (20.3) | 330 (67.6) | 158 (32.4) |  |
| **Monthly income (UGX)** |  |  |  | **0.002<sup>a</sup>** |
| <50,000 | 1,834 (76.4) | 1,187 (64.7) | 647 (35.3) |  |
| 50,001–100,000 | 485 (20.2) | 348 (71.8) | 137 (28.2) |  |
| >100,000 | 82 (3.4) | 63 (76.8) | 19 (23.2) |  |
| **Head of household** |  |  |  | **<0.001<sup>a</sup>** |
| Yes | 1,745 (72.7) | 1,216 (69.7) | 529 (30.3) |  |
| No | 656 (27.3) | 382 (58.2) | 274 (41.8) |  |
| **WFP prioritisation category (n=2,391)** |  |  |  | 0.486<sup>a</sup> |
| Category 1 | 281 (11.8) | 185 (65.8) | 96 (34.2) |  |
| Category 2 | 2,010 (84.1) | 1,333 (66.3) | 677 (33.7) |  |
| Category 3 | 100 (4.2) | 72 (72.0) | 28 (28.0) |  |
| **Perceived severity of illness** |  |  |  | **<0.001<sup>a</sup>** |
| Minor | 1,227 (51.1) | 713 (58.1) | 514 (41.9) |  |
| Severe | 1,158 (48.2) | 873 (75.4) | 285 (24.6) |  |
| Not sure | 16 (0.7) | 12 (75.0) | 4 (25.0) |  |
| **Perceived distance to facility** |  |  |  | **<0.001<sup>a</sup>** |
| Far | 1,599 (66.6) | 1,160 (72.5) | 439 (27.5) |  |
| Near | 802 (33.4) | 438 (54.6) | 364 (45.4) |  |
| **Relationship to patient** |  |  |  | **<0.001<sup>a</sup>** |
| Self | 739 (30.8) | 468 (63.3) | 271 (36.7) |  |
| Child | 954 (39.7) | 619 (64.9) | 335 (35.1) |  |
| Other relative or friend | 708 (29.5) | 511 (72.2) | 197 (27.8) |  |
| **CHW referral explanation** |  |  |  | **<0.001<sup>a</sup>** |
| Given and understood | 2,241 (93.3) | 1,539 (68.7) | 702 (31.3) |  |
| Given but not understood | 57 (2.4) | 33 (57.9) | 24 (42.1) |  |
| No reason given | 103 (4.3) | 26 (25.2) | 77 (74.8) |  |

Overall column: n (column %). Received letter and No letter columns: n (row %), so each row sums to 100%. Percentages may not total 100 because of rounding. CHW, community health worker; UGX, Ugandan shillings; WFP, World Food Programme. Bold P-values are significant i.e., < 0.05
<sup>a</sup> Pearson chi-square test.
<sup>b</sup> Two-sample t-test.

### Healthcare Referral Experiences by Receipt of Referral Letters

Healthcare referral experiences differed between respondents who received a referral letter and those who did not. A higher proportion of respondents who received a referral letter reported arriving at the health facility on the same day (69.6% vs. 52.9%), while a lower proportion reported arriving after more than one day (14.5% vs. 25.4%). The overall distribution of arrival times differed significantly between the two groups (p < 0.001). Respondents who received a referral letter more frequently reported positive reception by healthcare workers (92.0% vs. 88.0%; p = 0.002), although the difference was small. They also more frequently reported receiving the expected healthcare services (87.4% vs. 75.1%; p < 0.001). The largest difference was observed in post-referral communication: 75.4% of respondents who received a referral letter provided feedback to their CHW, compared with 38.1% of those who did not, a difference of 37.3 percentage points (p < 0.001).

In unadjusted analyses, receipt of a referral letter was associated with more timely facility arrival, more favorable healthcare facility experiences and greater post-referral communication with CHWs (Figure 1).

**Figure 1.**
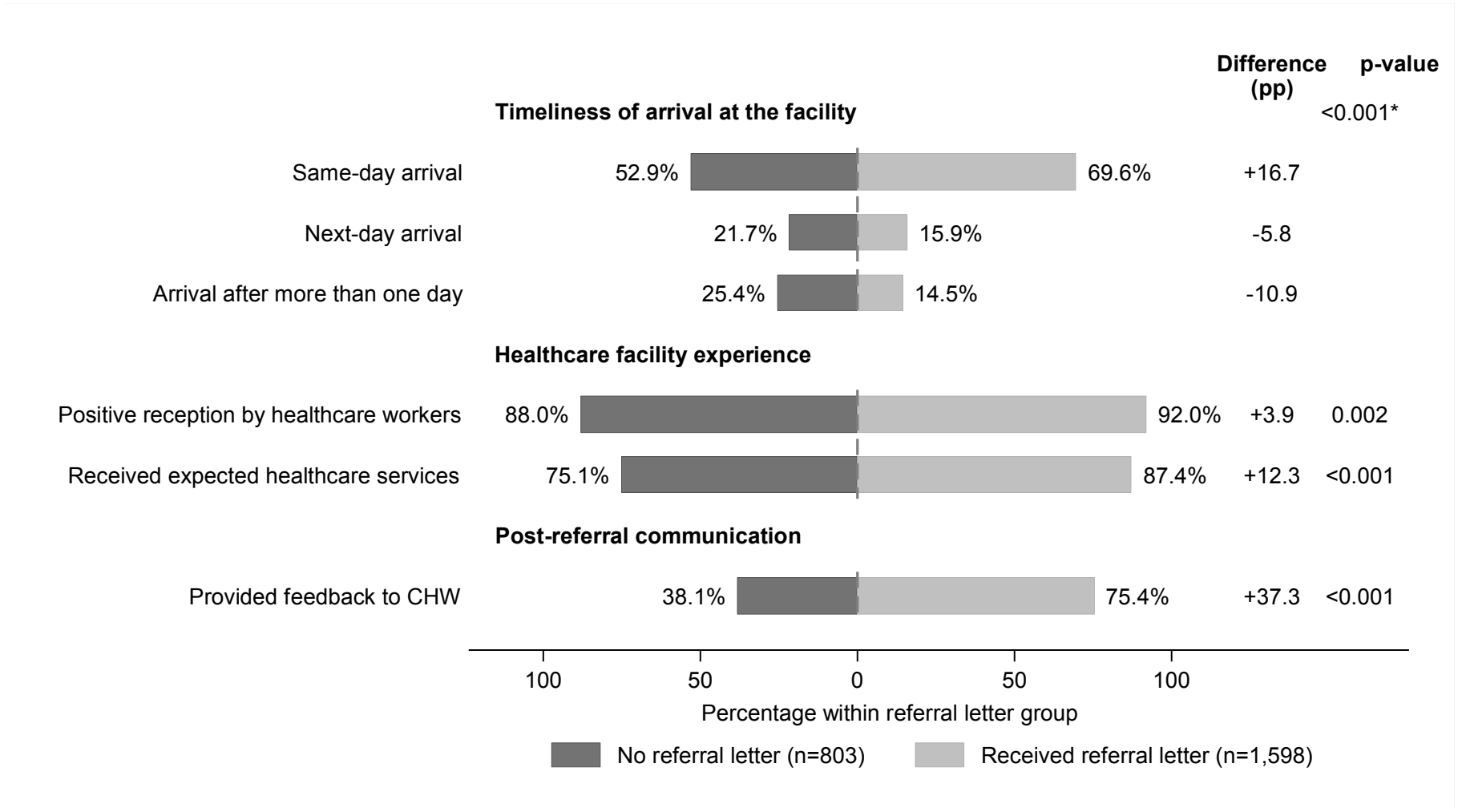
Differences in healthcare referral experiences according to receipt of a community health worker referral letter in a humanitarian setting in Uganda (N = 2,401). Percentage-point (pp) differences were calculated by subtracting the proportion among respondents who did not receive a referral letter from the proportion among those who received one. P-values were obtained using unadjusted statistical tests: Pearson’s chi-square test for the overall distribution of arrival times (*) and two-sided, two-sample z-tests for equality of proportions for the remaining indicators. CHW, community health worker.

### Association between referral letter receipt and healthcare referral experiences

After adjustment for geographical zone and respondent, household and illness-related characteristics, receipt of a referral letter remained significantly associated with all four referral experiences. Respondents who received a referral letter had a 32% lower prevalence of arrival at the health facility after more than one day (adjusted prevalence ratio [aPR] = 0.68; 95% CI: 0.57–0.81). Receipt of a referral letter was also associated with a higher prevalence of positive reception by healthcare workers (aPR = 1.06; 95% CI: 1.03–1.10) and receipt of expected healthcare services (aPR = 1.13; 95% CI: 1.08–1.18). The strongest relative and absolute associations were observed for post-referral communication, with respondents who received a referral letter having an 86% higher prevalence of providing feedback to their CHW (aPR = 1.86; 95% CI: 1.69–2.04) (Figure 2 & Table S1-S4 in supplementary materials).

**Figure 2.**
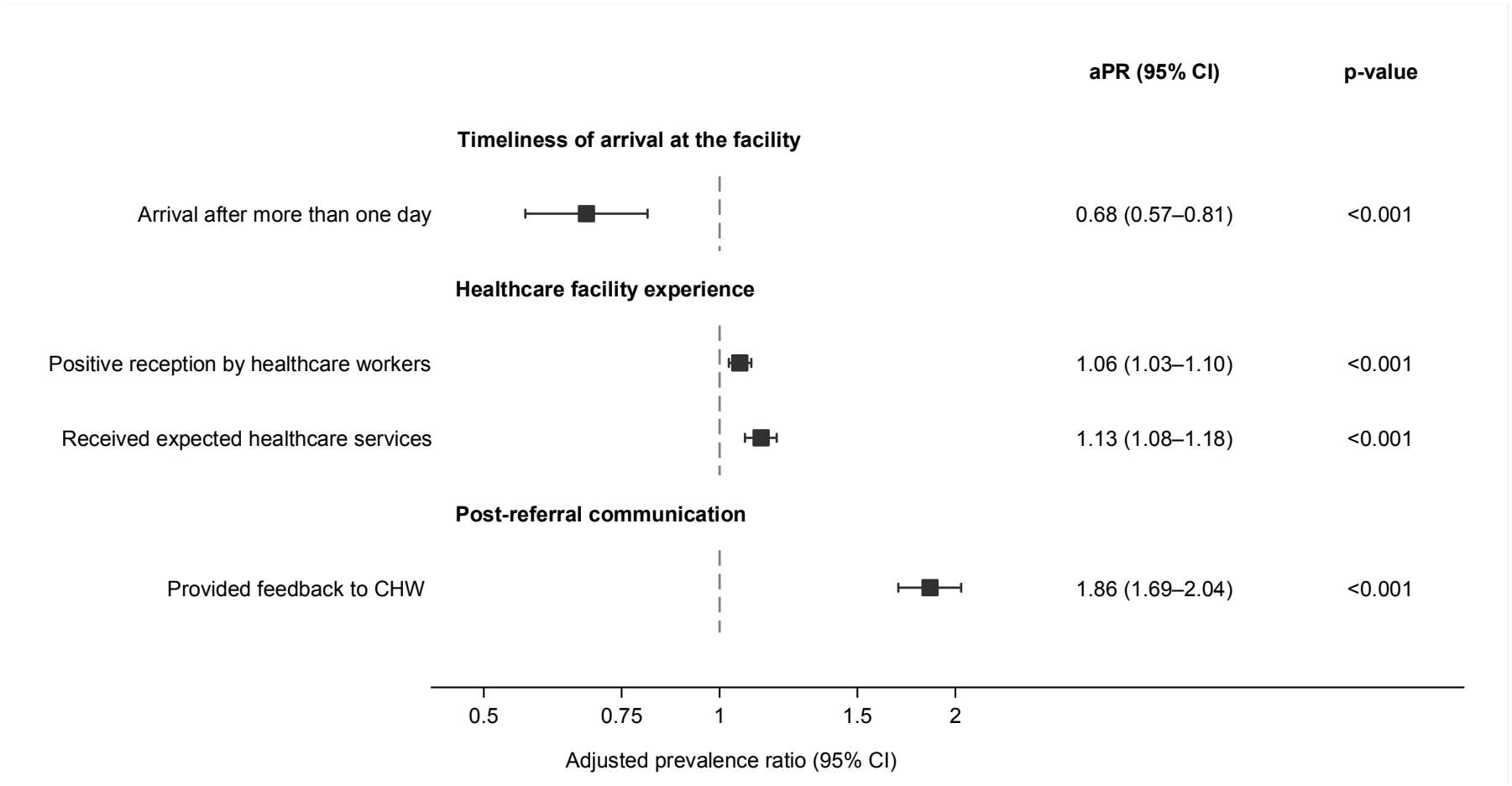
Adjusted associations between receipt of a community health worker referral letter and healthcare referral experiences in a humanitarian setting in Uganda. Squares represent adjusted prevalence ratios (aPRs), and horizontal bars indicate corresponding 95% confidence intervals. Respondents who did not receive a referral letter constitute the reference group. Estimates were obtained using modified Poisson regression with robust standard errors, adjusting for geographical zone, sex, age, education, monthly income, marital status, household headship, household size, WFP prioritization category, perceived illness severity, perceived distance to the health facility, availability of alternative care options and relationship of the respondent to the patient. The vertical dashed line represents the null value (aPR = 1).

## Discussion

This study demonstrates how referral letters issued by CHWs are associated with client health-seeking behaviors and care experiences at PHC facilities. Participants who received referral letters were more likely to arrive at the health facility on time compared to those without them. This observation was similar to a previous study by Ayiasi *et al. (2016)* who documented that a home visit, assessment and formal referral by a CHW increased timely care seeking for newborn illness (27). Within the Health Belief Model, a written referral letter may act as a cue to action, prompting patients to seek care right away (28). It may also reinforce the perceived severity of the illness and serve as a tangible reminder of the CHW’s verbal advice thereby motivating timely care-seeking (27, 29-31). However, this study did not measure these constructs, and CHWs may have been more likely to issue letters to patients with urgent conditions.

Patients with a referral letter were also more likely to report a better reception at the health facility. Signaling theory offers one explanation: a letter may act as a credible signal that a CHW has assessed the patient and judged facility care necessary, information that staff might not otherwise have (32). How staff respond may depend on their relationship with CHWs. Relational coordination theory proposes that shared goals, shared knowledge, mutual respect and effective communication improve coordination of care (33). Where such relationships exist, staff may be more inclined to recognize and act on a CHW’s letter (15, 34, 35). This response is not guaranteed, however: in Mozambique, some patients who presented referral slips still waited in the general queue (17). As this study did not measure staff perceptions or CHW–facility relationships, these explanations remain tentative.

Patients with referral letters were also more likely to report receiving the services they expected. This may reflect informational continuity, in which information from earlier care is used to guide current care (36). A referral letter may tell clinicians why the patient was referred and what the CHW observed, bypassing preliminary delays and proceed more rapidly to clinical consultation rooms for detailed assessment. Moreover, the initial clinical notes and assessments documented by the CHW provide facility clinicians with valuable context, helping them focus their evaluations and deliver more targeted care (15, 17, 37). It may also speed up triage, although we did not measure this. Alternatively, patients given letters may have had clearer needs, or a better understanding of which services to expect. Nevertheless, it is worth noting that self-referred clients and those presenting without prior CHW assessments still received care, ensuring inclusive access. This aligns with findings from a previous study in Northern Uganda, where patients who bypassed lower-level facilities were still attended to at higher-level ones (38).

Finally, clients who received referral letters were more likely to provide post-visit feedback to their CHW after receiving facility-based care. This finding aligns with a previous study conducted in Western Uganda (21). This may reflect relational continuity, an ongoing relationship between client and provider (36), with feedback allowing the CHW to continue follow-up at home. The letter may also prompt feedback directly where it includes a return section. Having experienced a structured and supportive referral pathway, moreover, complemented by their perceptions that CHWs were skilled, knowledgeable in addition to being trusted members in the community, these clients likely felt a heightened sense of responsibility to inform the CHW of their clinical outcomes, thereby supporting accurate community record-keeping and subsequent patient follow-up and monitoring (15). Contrary to this observation, previous studies have also documented how incomplete communication loops arise especially if clients seek care in private facilities (31) and also if health workers disregard CHW patient referral forms (39).

## Strengths and Limitations

The major strengths were the use of a relevant study population (refugees) and an adequate sample size which supported statistical power and more stable estimates. Limitations were; the cross-sectional design prevents causal conclusions. Differences in objective illness severity, distance or CHW practice may partly explain the associations observed. Experiences were self-reported and may be affected by recall and social desirability bias. Enumerators paraphrased some questions, which may have introduced inconsistency. As a secondary analysis, the study was limited to variables collected in the original survey.

## Conclusions

Among CHW-referred patients in Palabek, receiving a written referral letter was associated with timelier arrival, a more positive reception by health workers, receipt of expected services and more frequent feedback to the CHW. To strengthen the continuum of primary health care, District Health Teams and implementing partners should institutionalize referral documentation by ensuring a consistent and reliable supply of referral forms to CHWs. The more positive reception reported by patients with letters suggests that facility staff recognize and respond to CHW referrals. Because facility staff change over time, this recognition cannot be assumed. Regular orientation of facility-based health workers on the CHW program and their role in the referral network may help sustain it, including encouraging staff to receive referred patients respectfully. Staff should also complete the feedback section of referral forms, as patients with letters were more likely to report back to their CHW, and this would close the communication loop. Longitudinal or intervention studies are needed to determine whether referral letters themselves improve care. Implementation research should also assess whether digital referral tools are feasible, acceptable and effective in refugee settlements compared with paper forms.

## Data Availability

The data sets used and/or analyzed during the current study are available from the corresponding author on reasonable request

## Abbreviations

CBDS: Community Based Disease Surveillance
CHS: Community Health System
CHW: Community Health Worker
HW: Health Worker
ICCM: Integrated Community Case Management
IDP: Internally Displaced Person
IRC: International Rescue Committee
OPM: Office of the Prime Minister
PHC: Primary Health Care
RCCE: Risk Communication Community Engagement
UGX: Uganda Shilling
UHC: Universal Health Coverage
UNHCR: United Nations High Commissioner for Refugees
VHT: Village Health Team
WFP: World Food Program

## Declarations

### Ethics approval and consent to participate

Ethical approval was obtained from the Makerere University School of Public Health Higher Degrees, Research and Ethics Committee with reference number 362. Administrative clearance was obtained from the Lamwo District Health Office and the Office of the Prime Minister. Informed consent was obtained from all participants before data collection. Data were anonymized prior to analysis to protect participant confidentiality.

### Consent for publication

Not applicable

### Competing interests

The authors declare that they have no competing interests.

### Funding

There was no specific funding for this study.

### Authors’ contributions

EA conceptualized the study, supervised data collection and drafting the manuscript. KB conducted data analysis, reviewed and edited manuscript draft. All authors read and approved the final manuscript.

## Acknowledgements

The authors are grateful to the International Rescue Committee (Uganda) for their comprehensive support of the health system in Lamwo district, spanning community-based services to tertiary sites. Special thanks are due to the CHWs, community members, and refugee leaders in Palabek settlement, whose feedback directly informed service improvements. Additionally, we acknowledge the leadership of UNHCR and the OPM, whose guidance and financial investments have been pivotal in advancing health outcomes in Palabek settlement.

## Notes

### Competing Interest Statement

The authors have declared no competing interest.

### Author Declarations

Makerere University School of Public Health Higher Degrees, Research and Ethics Committee with reference number 362

